# Can a pretrained computer-vision model guess age, sex, and vertebral level from a lumbar radiograph? A multi-task DINOv3 feasibility study

**DOI:** 10.64898/2026.12.28.26371590

**Authors:** Wai Lok Yeung, Tess Tsoi, Cheng Chung Kwan

**Affiliations:** Department of Orthopaedics and Traumatology, Princess Margaret Hospital, Hong Kong

**Author notes:** Correspondence: Wai Lok Yeung.

**Keywords:** lumbar spine radiographs, vision transformer, DINOv3, vertebral localisation, age estimation, sex classification, deep learning

## Abstract

**Background:** Lumbar spine radiographs are routinely acquired in orthopaedic practice. Automated vertebral-level localisation and demographic inference could support structured reporting and data quality control. We asked whether a single pretrained computer-vision model can jointly estimate age, classify recorded sex, and localise vertebral bodies L1–L5 on lumbar spine radiographs.

**Methods:** We used 2,000 cases from the public BUU lumbar spine radiograph dataset (paired anteroposterior [AP] and lateral [LA] views; 4,000 images; a subset of the 3,600-patient cohort described in the dataset publication [6]). Vertebral body bounding boxes were derived from endplate-line annotations by sorting lines cranio-caudally and pairing consecutive superior and inferior endplates into up to five boxes (L1–L5); these boxes are heuristic pseudo-labels rather than manually adjudicated annotations. A DINOv3-S/16 Vision Transformer (`vit_small_patch16_dinov3_qkvb.lvd1689m`) was fine-tuned with three heads for age regression (L1 loss), sex classification (cross-entropy), and per-level box regression (masked SmoothL1 plus generalised IoU loss). Evaluation used a 200-case evaluation partition described as a fixed 10% case-level holdout (400 images: 200 AP and 200 LA). We report age mean absolute error (MAE), root mean square error (RMSE), bias and Pearson *r*; sex accuracy with class-specific sensitivity; and mean intersection-over-union (IoU) and IoU@0.50, overall and by view.

**Results:** On the 200-case evaluation partition, age MAE was 2.08 years (RMSE 3.20; *r* = 0.983; bias +0.03 years) overall, 1.88 years on AP views and 2.28 years on LA views. Sex classification accuracy was 99.5% (398/400 images; 95% exact binomial CI 98.2–99.9; 277/278 female images and 121/122 male images correctly classified). Overall mean localisation IoU was 0.646 and IoU@0.50 was 0.793; localisation was higher on AP than on LA views (mean IoU 0.732 vs 0.560; IoU@0.50 0.946 vs 0.639). Exact agreement with 10-year age bands was 319/400 images (79.8%; 95% CI 75.5–83.6).

**Conclusions:** On a single public dataset and one 200-case evaluation partition, a single DINOv3 backbone jointly fitted age, sex and vertebral-localisation targets, with lower localisation accuracy on lateral views and against heuristic pseudo-label boxes. These initial results are encouraging: one pretrained backbone can read a lumbar radiograph for multiple clinically meaningful attributes, suggesting a practical path toward built-in data-quality checks (for example, flagging age or sex fields that disagree with the image), automated vertebral-level support for structured reporting, and reusable pretraining features for future spine foundation models. Larger multi-centre open datasets with manual reference annotations, open code and weights, and external validation are the next steps to realise this potential.

## 1 Introduction

Lumbar spine radiographs are routinely acquired in orthopaedic practice for the assessment of alignment and degenerative change. Reliable identification of vertebral levels L1–L5 is a prerequisite for level-specific reporting and measurement, and accurate demographic metadata such as age and sex are used for stratification and quality control. Manual level labelling and metadata entry are routine parts of radiology and clinic workflows, and automated image-based inference could provide a cross-check. To our knowledge, a single vision model has not been evaluated for concurrent vertebral localisation and demographic inference on public lumbar spine radiographs.

Self-supervised Vision Transformers (ViTs) such as those in the DINO family learn visual representations that transfer to downstream tasks [1–4]. DINOv3 extends this line of work with large-scale self-supervised pretraining and distilled feature models [1]; to our knowledge, it has not been evaluated in a multi-task setting on lumbar spine radiographs. Multi-task learning can share representations across related outputs and regularise feature learning by coupling global image-level targets with spatial targets [5]. The public BUU lumbar spine dataset provides paired anteroposterior (AP) and lateral (LA) views with endplate-line annotations [6,7], creating an opportunity to test a multi-task model for age regression, sex classification, and vertebral localisation on a common dataset.

We therefore developed and internally evaluated a DINOv3-S/16 model with three task heads on the BUU dataset. The study was designed to estimate how well a single shared backbone fitted these three targets under a case-level split that prevented AP and LA views of the same case from being divided between training and evaluation. We report overall and view-stratified metrics and per-level localisation distributions, and we state explicitly where the evidence is limited. This is a model-development and internal-validation study on one public dataset; no external validation, prospective evaluation, or clinical deployment assessment was performed.

## 2 Methods

### 2.1 Study design and reporting

We performed a retrospective secondary analysis of a publicly available, de-identified dataset. The study is a model-development and internal-validation study using a single case-level evaluation partition (reported as a fixed 10% holdout). The report is organised with reference to the TRIPOD+AI statement for prediction-model studies using regression or machine learning methods [12] and the CLAIM checklist for medical-imaging AI [13]. Items that were not reported in the original analysis are stated as limitations.

### 2.2 Dataset

We used the publicly available BUU lumbar spine radiograph dataset [6,7] (accessed 30 December 2025 at https://services.informatics.buu.ac.th/spine/). The dataset publication describes 3,600 patients (7,200 images; age range 6–97 years) [6]; the release analysed here contained 2,000 unique cases with paired AP and LA views (4,000 images total; Table 1), with ages from 6 to 95 years (mean *±* SD 56.38 *±* 17.31 years). The rule by which this 2,000-case subset was selected from the larger published cohort, and the release version analysed, were not documented. Each case contributed two images at the same recorded age and sex. Filenames encode the case identifier, sex, age and view; these fields supplied the labels and the case-level split assignments. A formal audit of potential non-image leakage (for example, from filenames, header fields or burned-in image text) was not available. Each image has a corresponding comma-separated file containing endplate line segments.

**Table 1.** Analysed dataset (2,000-case subset of the BUU lumbar spine release) and evaluation set.

| **Characteristic** | **Analysed dataset** | **Evaluation set** |
|---|---|---|
| Cases, *n* | 2,000 | 200 |
| Images, *n* | 4,000 (2,000 AP; 2,000 LA) | 400 (200 AP; 200 LA) |
| Age, years, range | 6–95 | 10–89 (observed bands) |
| Age, years, mean ± SD | 56.38 ± 17.31 | Not reported |
| Female, images (cases) | 2,636 (65.9%); 1,318 (65.9%) | 278 (69.5%); 139 (69.5%) |
| Male, images (cases) | 1,364 (34.1%); 682 (34.1%) | 122 (30.5%); 61 (30.5%) |

*Counts are numbers of images; case counts are given after the semicolon. Because every case contributed one AP and one LA image, image counts are twice the case counts. Evaluation-set sex counts were derived from the sex confusion matrix (Figure 4); age-band counts are in Table 3. The exact age range and mean ± SD of the evaluation set were not reported; observed bands spanned 10–19 to 80–89 years. The BUU-LSPINE publication describes a larger cohort of 3,600 patients (7,200 images; age range 6–97 years) [6]. AP, anteroposterior; LA, lateral.*

### 2.3 Reference boxes derived from endplate lines

Vertebral body bounding boxes were derived from the per-image endplate line annotations with a deterministic rule: (1) segments were sorted by vertical midpoint from cranial to caudal; (2) consecutive superior and inferior segments were paired to form vertebral body rectangles. When the number of segments was odd (commonly in LA views), the single segment whose removal minimised the variance of the paired vertical spacings was dropped, and up to five boxes (L1–L5) were formed. Missing levels were padded and masked during training and loss computation.

These boxes are heuristic pseudo-labels derived from endplate lines, not manually adjudicated bounding-box annotations. The numbers of images yielding fewer than five boxes, the per-level missingness by view, and the coordinate normalisation and clipping rules were not reported.

### 2.4 Model and training

We fine-tuned a DINOv3-S/16 ViT backbone (`vit_small_patch16_dinov3_qkvb.lvd1689m`) implemented in `timm` [1,8]. Three heads shared the backbone representation: (1) an age regression head producing a scalar, trained with L1 loss; (2) a sex classification head producing two logits, trained with cross-entropy loss; and (3) a box regression head producing 5 *×* 4 normalised coordinates, trained with masked SmoothL1 and generalised IoU loss. Training used AdamW [9,10] with a learning rate of 5 *×*10^*−*5^, weight decay 0.01, batch size 8, 80 epochs and a cosine learning-rate schedule. Bounding-box-aware augmentation was applied through joint transforms (random affine, horizontal flip, colour jitter), with geometric transforms applied consistently to images and box labels. Training and evaluation were implemented in PyTorch (`train_dinov3.py`, `extended_eval.py`).

Input image resolution and patch grid, head architecture (token or pooling strategy, layer widths and activations), relative loss weights, the extent of backbone fine-tuning, parameter count, augmentation parameter ranges, random seeds, training and validation partition sizes, the model-selection and stopping rule, and hardware and software versions were not reported.

### 2.5 Evaluation protocol and metrics

All splits were formed at the case level so that AP and LA views from the same case were never separated between training, validation and evaluation. The evaluation partition was described as a fixed 10% case-level holdout of 200 cases (400 images: 200 AP and 200 LA). The sizes and random seed of the remaining training and validation partitions were not reported, and it was not documented whether the 200-case evaluation partition was untouched during model, checkpoint or threshold selection.

Reported metrics were: for age, mean absolute error (MAE), root mean square error (RMSE), bias (mean predicted minus actual age) and Pearson correlation coefficient, with scatter and residual plots interpreted alongside Bland–Altman principles [11]; for sex, accuracy, the confusion matrix, and class-specific sensitivity; for localisation, mean intersection-over-union (IoU) per level and overall, and the proportion of boxes with IoU *≥* 0.50 (IoU@0.50). The original protocol specified IoU@0.25 and IoU@0.50 thresholds; only IoU@0.50 was reported. The exact IoU aggregation rule and the handling of levels with missing reference boxes in denominators were not reported. As a descriptive secondary measure, continuous age predictions were grouped into 10-year bands (10–19 through 80–89 years) and exact band agreement was calculated. Overall metrics pool the 400 images from the 200 evaluation cases (200 AP and 200 LA).

Confidence intervals were not reported in the original analysis. For this report, exact binomial (Clopper–Pearson) 95% intervals were calculated for the reported image-level proportions (sex accuracy, class-specific sensitivity, and 10-year age-band agreement); these intervals treat images as independent and do not account for the paired AP and LA views from the same case.

### 2.6 Ethics, informed consent, and AI authoring tools

Institutional review board approval and informed consent were not required because the BUU dataset is publicly available and de-identified. All images were de-identified before analysis and no protected health information was used in training or evaluation. Codex CLI and ChatGPT were used for coding assistance.

## 3 Results

### 3.1 Evaluation set composition

The evaluation set comprised 200 cases (400 images; 200 AP and 200 LA). The sex confusion matrix indicates 278 female images (139 cases) and 122 male images (61 cases); the 10-year age-band counts are summarised in Table 3. Overall metrics in Table 2 pool both views. Example outputs are shown in Figure 1.

**Table 2.** Performance on the 200-case evaluation set, overall and by view, against heuristic endplate-derived pseudo-label boxes.

| **Metric** | **Overall** | **AP** | **LA** |
|---|---|---|---|
| Images, *n* | 400 | 200 | 200 |
| Cases, *n* | 200 | 200 | 200 |
| Age MAE, years | 2.08 | 1.88 | 2.28 |
| Age RMSE, years | 3.20 | 3.04 | 3.35 |
| Age bias, years | +0.03 | −0.05 | +0.12 |
| Age Pearson *r* | 0.983 | 0.984 | 0.981 |
| Sex accuracy | 0.995 (398/400; 95% CI 98.2–99.9) | 0.995 | 0.995 |
| Sex sensitivity, female | 0.996 (277/278; 95% CI 98.0–99.99) | — | — |
| Sex sensitivity, male | 0.992 (121/122; 95% CI 95.5–99.98) | — | — |
| Localisation mean IoU | 0.646 | 0.732 | 0.560 |
| Localisation IoU@0.50 | 0.793 | 0.946 | 0.639 |
| 10-year age-band exact agreement | 0.798 (319/400; 95% CI 75.5–83.6) | — | — |

*Overall values pool the 400 images from the 200 evaluation cases; the AP and LA columns describe the same 200 cases. Evaluation metrics compare model boxes with heuristic pseudo-label boxes derived from endplate-line annotations, not with manually annotated boxes. Sex sensitivity and age-band agreement were derived from the evaluation-set confusion matrices (Figure 4). The 95% confidence intervals are exact binomial (Clopper–Pearson) intervals calculated for this report; they treat images as independent and do not account for paired AP/LA views from the same case. Confidence intervals for age and IoU metrics were not reported. IoU, intersection-over-union; MAE, mean absolute error; RMSE, root mean square error.*

**Table 3.** Evaluation-set age-band distribution.

| **Age band (years)** | **Images,** *n* |
|---|---|
| 10–19 | 14 |
| 20–29 | 20 |
| 30–39 | 26 |
| 40–49 | 52 |
| 50–59 | 86 |
| 60–69 | 92 |
| 70–79 | 84 |
| 80–89 | 26 |
| **Total** | **400** |

*Counts are row totals of the 10-year age-band confusion matrix (Figure 4) and describe the 400 images from the 200 evaluation cases.*

**Figure 1:**
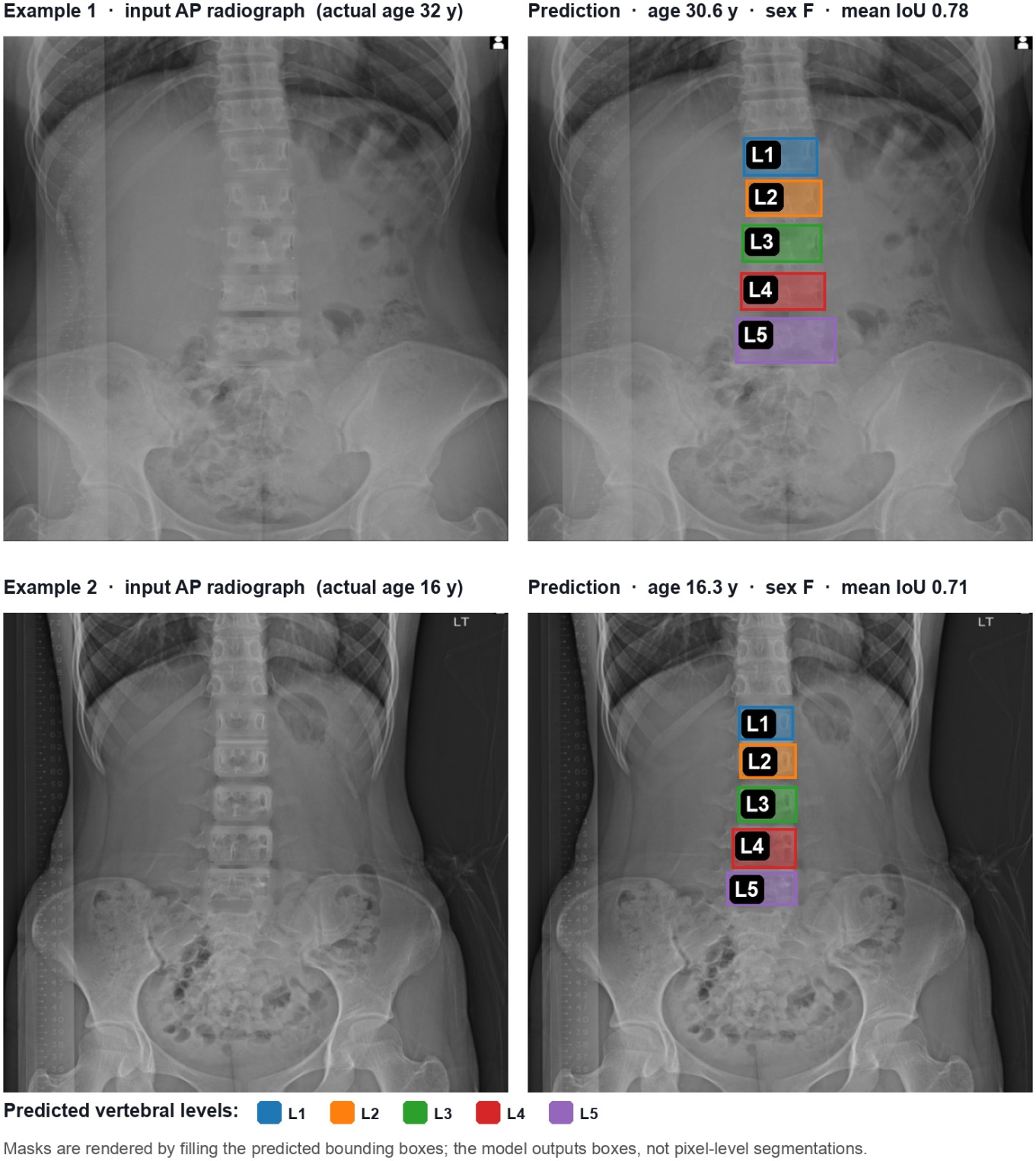
Example model outputs on two evaluation-set anteroposterior (AP) radiographs. Left: input radiograph. Right: predicted age and sex, and vertebral-level masks L1–L5 rendered by filling the model-predicted bounding boxes; the panel header gives the mean IoU of the predicted boxes against the heuristic endplate-derived reference. The two cases (actual ages 32 and 16 years; recorded sex female) were selected as illustrations and are not a formal error analysis. The model outputs boxes, not pixel-level segmentations; the colour key for vertebral levels is shown at the bottom.

### 3.2 Age regression

On the 200-case evaluation set, predicted and actual ages showed strong linear agreement (Figure 2A), with an MAE of 2.08 years, RMSE 3.20 years, Pearson *r* = 0.983 and mean bias of +0.03 years (Table 2). By view, MAE was 1.88 years on AP images and 2.28 years on LA images; bias was *−* 0.05 and +0.12 years, respectively. Residual dispersion was wide across middle and older ages: the largest positive residual (approximately +19 years) occurred near age 42, and negative residuals reached approximately *−* 13 years at ages 70–88, whereas residuals in the youngest age bands were comparatively tight (Figure 2B). Absolute errors were right-skewed, with most errors below 5 years and a sparse tail extending to approximately 19 years (Figure 3A).

**Figure 2:**
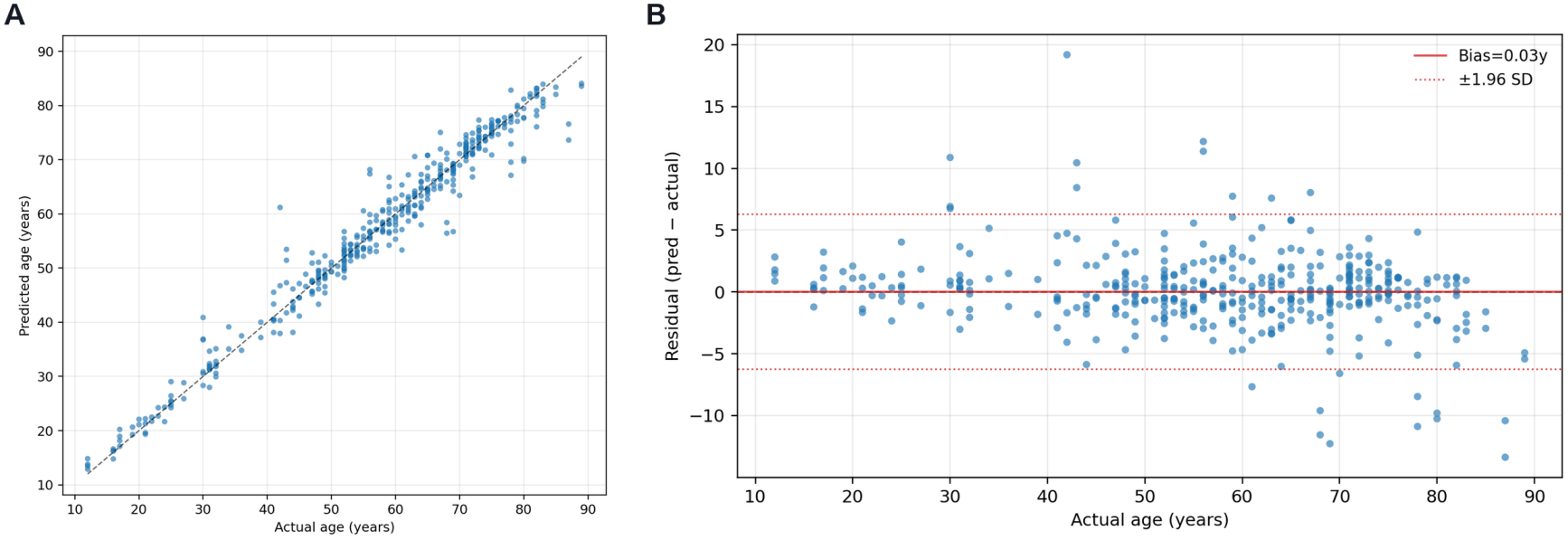
Age agreement on the 400 evaluation-set images (200 cases). (A) Predicted versus actual age; the dashed line is identity (MAE 2.08 years; Pearson *r* = 0.983). (B) Residuals (predicted minus actual age) versus actual age; the solid line marks mean bias (+0.03 years) and dotted lines mark the *±*1.96 SD limits.

**Figure 3:**
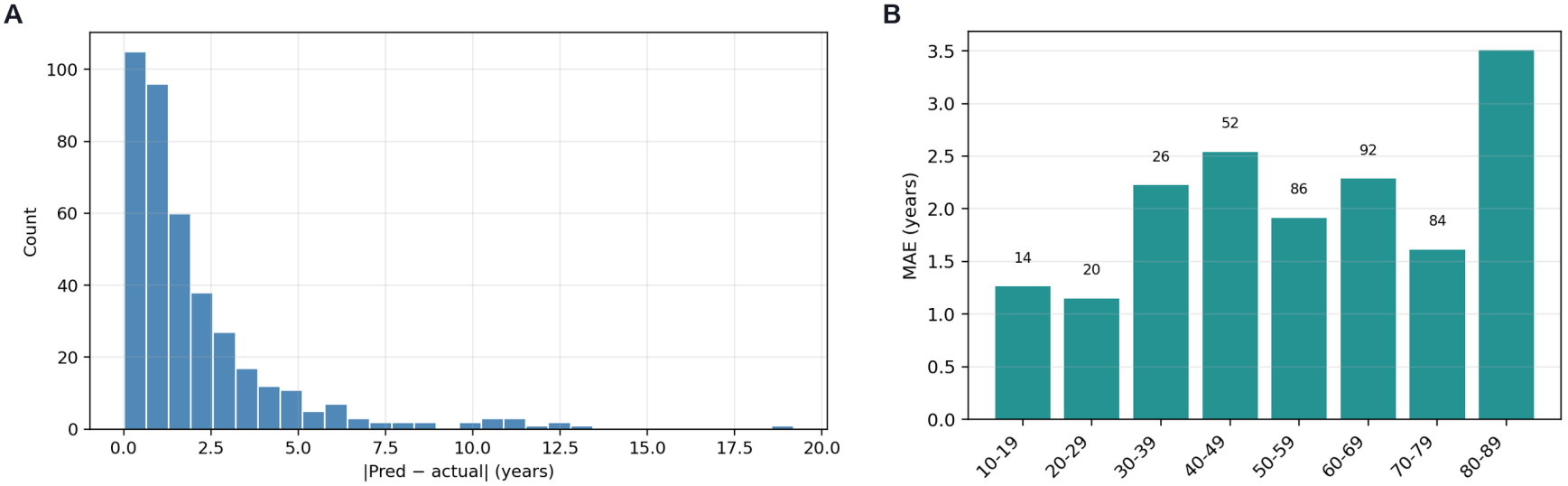
Age error distributions. (A) Distribution of absolute age errors on the 400 evaluation-set images. (B) Mean absolute age error by 10-year age band; numbers above the bars are numbers of images in each band (400 images total).

Exact agreement with 10-year age bands was 319 of 400 images (79.8%; 95% CI 75.5–83.6; Figure 4B). Age MAE by decade ranged from approximately 1.1 years in the 20–29-year band (*n* = 20 images) to approximately 3.5 years in the 80–89-year band (*n* = 26 images), with no monotonic pattern across bands (Figure 3B).

**Figure 4:**
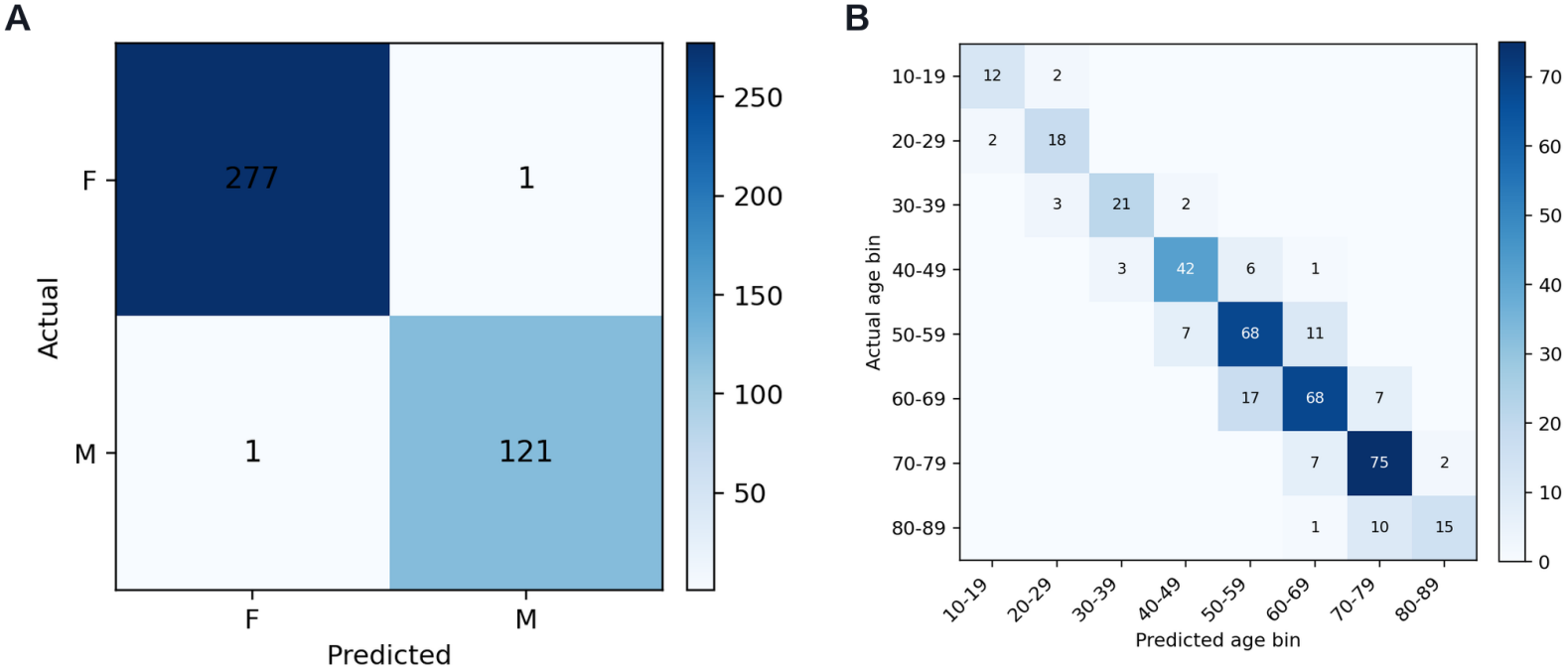
Classification performance on the 400 evaluation-set images. (A) Sex confusion matrix: rows are actual sex and columns predicted sex; 277/278 female images and 121/122 male images were correctly classified. (B) Confusion matrix of 10-year age bands (actual versus predicted); exact agreement was 319/400 images (79.8%).

### 3.3 Sex classification

Sex classification accuracy was 99.5% (398/400 images; 95% CI 98.2–99.9; Table 2; Figure 4A). Of 278 female images, 277 were classified correctly (sensitivity 99.6%; 95% CI 98.0–99.99) and one was misclassified as male; of 122 male images, 121 were classified correctly (sensitivity 99.2%; 95% CI 95.5–99.98) and one was misclassified as female. Because each case has one recorded sex, the two misclassified images (one female and one male) must come from two different cases; case-level sex classification accuracy was not reported. Per-view accuracy was 0.995 on both AP and LA views.

### 3.4 Vertebral localisation

Overall mean IoU for L1–L5 localisation was 0.646 and IoU@0.50 was 0.793 against heuristic endplate-derived pseudo-label boxes (Table 2). Localisation was substantially stronger on AP than on LA views: mean IoU 0.732 vs 0.560, and IoU@0.50 0.946 vs 0.639. Mean IoU by vertebral level was similar in point estimates, at approximately 0.62–0.66 across L1–L5, while per-image IoU distributions were wide and overlapped across levels (Figure 5). Figure 1 shows two illustrative evaluation-set cases with the predicted vertebral-level masks and per-image summary text; these examples were selected for illustration and were not a formal error analysis.

**Figure 5:**
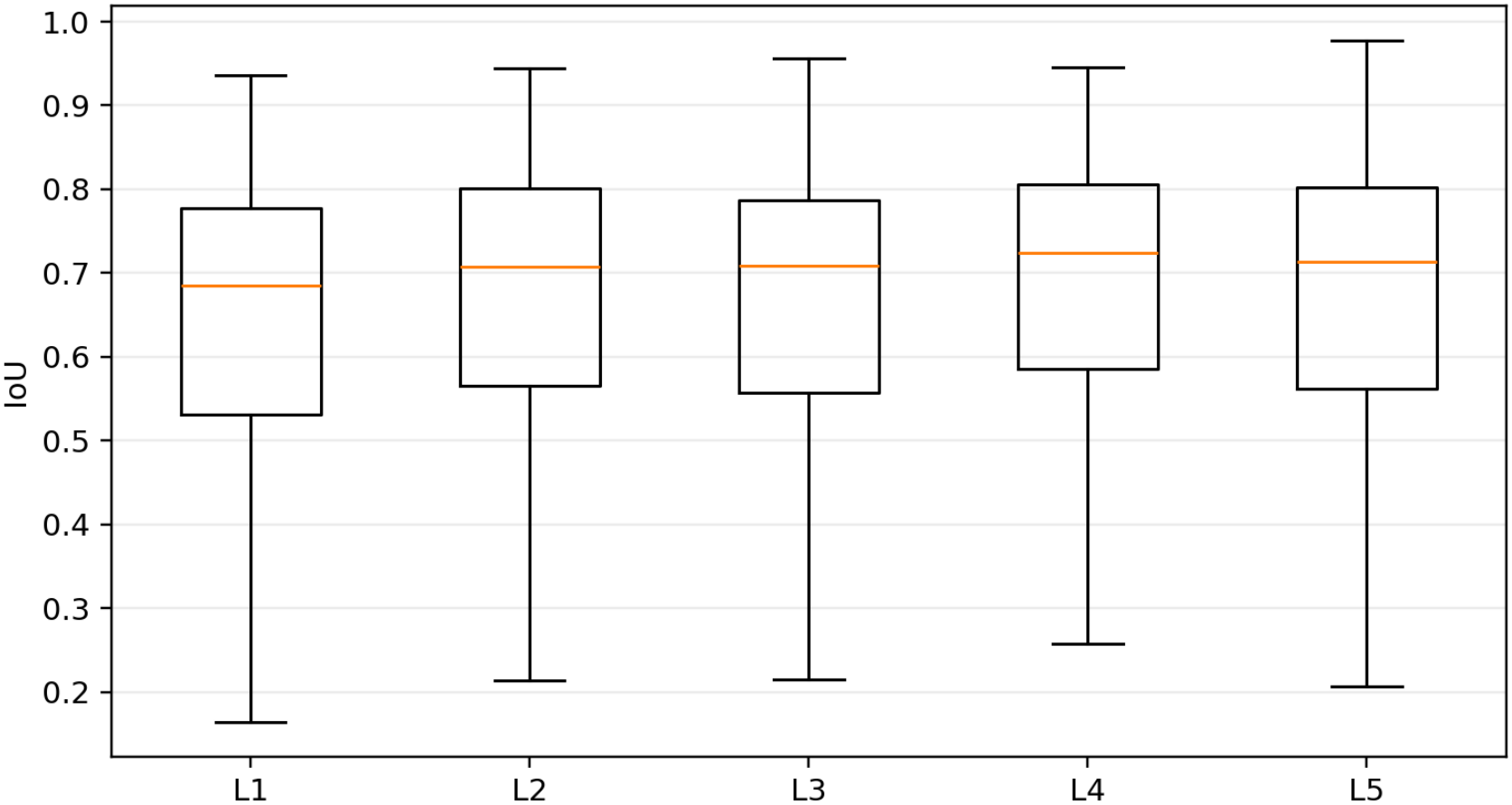
Distribution of per-image IoU by vertebral level (L1–L5) against heuristic endplate-derived pseudo-label boxes on the evaluation set (box plots).

## 4 Discussion

In this single-dataset model-development study, one DINOv3-S/16 backbone was jointly fine-tuned for age regression, sex classification and L1–L5 vertebral body localisation on lumbar spine radiographs. On a 200-case evaluation set described as a fixed holdout, age MAE was 2.08 years, sex accuracy was 99.5% (398/400 images), and mean localisation IoU was 0.646 (IoU@0.50 0.793) against heuristic boxes derived from endplate-line annotations. Localisation was markedly weaker on LA than on AP views and performance was not externally validated. These findings support technical feasibility on this dataset; they do not establish clinical validity, generalisability, or readiness for clinical use.

The age and sex results are striking and warrant cautious interpretation. DINOv3 features are expected to capture global image structure, and age-related skeletal and soft-tissue changes as well as sex-related anatomy are plausible sources of signal. However, the design cannot separate such anatomical signal from technical or acquisition cues, including image processing style, positioning, or cohort composition at the single contributing centre. No ablation, saliency or other interpretability analysis was performed, and shortcut learning cannot be excluded. The age errors also varied across the age range, with the largest decade-specific MAE in the 80–89-year band and wide individual residual dispersion across middle and older ages, and no calibration analysis was reported. Age estimates from this model should therefore be regarded as an academic benchmark output on this dataset, not as a clinical measurement.

The AP–LA difference in localisation is consistent with the greater anatomical superimposition and lower endplate contrast often encountered on lateral projections, but that explanation is a hypothesis. An equally plausible contributor is the pseudo-label derivation: the odd-line dropping rule was applied commonly on LA views, and errors in reference-box construction would directly reduce measured IoU. Because the boxes are heuristic pseudo-labels rather than adjudicated manual annotations, the localisation metrics estimate agreement with endplate-derived targets, not anatomical accuracy. Mean IoU by level was similar across L1–L5, but per-image variation was wide. Whether this variation reflects pathology, body habitus, projection quality, or label noise was not examined.

The BUU dataset was released for spondylolisthesis detection [6], and the tasks, labels and metrics in this study differ from prior work on that release. We did not include single-task, frozen-backbone or other baseline models, and therefore cannot assess whether multi-task training improved any task relative to alternatives, or how DINOv3 compares with other architectures on this dataset. Likewise, the study did not evaluate external data; the reported metrics therefore describe internal performance on one held-out subset of a single-centre Thai dataset and should not be generalised to other populations, scanners or clinical settings.

### Limitations

First, this is a single-dataset internal-validation study with one 200-case evaluation partition (reported as a fixed 10% case-level holdout), no external validation, and no confirmation that the partition was untouched during model selection; the partition is small (200 cases; 400 images) and paired views are correlated, so precision is limited. Confidence intervals were not reported in the original analysis; the exact binomial intervals added here for image-level proportions treat images as independent and do not account for paired-view clustering. Potential leakage of case identifiers or demographic labels through non-image inputs, and the presence of burned-in text or overlays within the images, have not been formally audited. The analysed 2,000-case dataset (4,000 images; ages 6–95 years) is smaller than the 3,600-patient cohort (7,200 images; ages 6–97 years) described in the BUU-LSPINE publication [6], and the rule used to select the 2,000-case subset was not documented.

Second, the localisation reference is a heuristic endplate-line derivation that was not validated against manual box annotations, the frequency of missing derived boxes by view was not reported, and the pre-specified IoU@0.25 threshold was not reported. The model was evaluated without comparator models: no baselines, ablations or view-conditioned models were compared, so the benefit of multi-task learning and the effect of the DINOv3 backbone remain untested. Several methodological details required for reproducibility were not reported, including partition sizes, random seeds, input resolution, head architecture, loss weights, model-selection rule, software and hardware details, the IoU aggregation rule, and the source code and weights. The data come from one centre and include paediatric to older adult ages (6–95 years); performance across demographic subgroups, image-quality strata and pathological spines was not analysed, and the sex classifier was trained and evaluated on a binary sex field recorded in the dataset rather than on a verified gender measure. Finally, no interpretability analysis was performed, so the anatomical or technical basis of age and sex predictions remains speculative.

### Research priorities

Priorities are to audit leakage rigorously, publish code and weights, report case-level uncertainty and confidence intervals, derive and validate manual vertebral-box or segmentation references, and test baselines and ablations (single-task models, frozen backbones, view-conditioned heads, and alternative backbones). External and multi-centre validation, subgroup fairness and error analysis, and prospective workflow evaluation would substantiate any clinical application.

### Translational potential

The same three outputs that make this a model-development benchmark also sketch a practical clinical role. Because the model infers age, recorded sex and vertebral level directly from the radiograph, it could sit alongside the reporting workflow as an independent consistency check: silently comparing image-derived estimates with the demographic fields already attached to a study and flagging discrepancies (for example, an age or sex field inconsistent with image appearance) for human review. Such flags are not diagnoses, but they target a real safety problem – wrong-patient or mis-linked studies and corrupted metadata – and could be evaluated in a prospective quality-assurance study without changing image acquisition. Similarly, predicted L1–L5 boxes can pre-populate vertebral levels in structured reports, supporting level-specific documentation and reducing manual keying; the lateral-view gap makes this most immediately testable on AP radiographs. These are hypotheses for workflow evaluation, not validated benefits: specificity, alert burden and radiologist trust would all need to be measured.

### Foundation-model pretraining and open data

The broader value of this work may lie less in the specific heads and more in the backbone. Multi-task supervision on clinically meaningful attributes offers a reusable pretraining recipe: the fine-tuned DINOv3 weights can initialise models for spine pathology (for example, spondylolisthesis or degeneration), and the approach can be scaled to a spine-specific foundation model. Domain-specific pretraining clearly matters: SKELEX, pretrained with masked autoencoding on more than 1.2 million musculoskeletal radiographs, outperformed general natural-image and medical-domain baselines across twelve tasks and released its pretrained weights for academic research [14]. Our model makes the complementary point that a general-purpose pretrained backbone, fine-tuned on only a few thousand radiographs, can already support three tasks at once. Closing the gap will require scale and openness: larger multi-centre, de-identified radiograph datasets with manual vertebral-box annotations and standardised metadata, released under terms that permit training and benchmarking, together with open code, open pretrained weights and shared evaluation splits. Public resources such as BUU-LSPINE [6,7] are essential catalysts; expanding their scale, diversity and annotation depth – and building an open benchmark for spine radiograph foundation models – would accelerate progress for the whole musculoskeletal AI community.

## 5 Conclusions

In a single public dataset and one 200-case evaluation partition, a DINOv3-S/16 multi-task model achieved an age MAE of 2.08 years, sex accuracy of 99.5%, and mean localisation IoU of 0.646 against heuristic vertebral boxes derived from endplate lines, with noticeably lower localisation performance on lateral views. These results point to a practical breakthrough: one pretrained backbone can read a lumbar radiograph for vertebral level, age and recorded sex simultaneously, opening a route to embedded data-quality checks (such as flagging mismatched demographic fields), automated vertebral-level support in structured reporting, and reusable pretraining features for the next generation of spine and musculoskeletal foundation models. The opportunity is clear, but progress now hinges on data and transparency; larger multi-centre open-source radiograph datasets, manual reference annotations, and openly shared code and weights can move the field quickly from promising feasibility to robust, equitable medical AI.

## Declarations

### Ethics approval and consent to participate

Institutional review board approval and informed consent were not required because the BUU dataset is publicly available and de-identified.

### Data availability

The BUU lumbar spine dataset is publicly available [6,7]. The analysed 2,000-case subset and the data provider’s terms of use apply; the dataset version was not documented.

### Code availability

The training and evaluation scripts (`train_dinov3.py`, `extended_eval.py`) were part of the study analysis. No public repository, archive DOI or trained model weights were available at the time of writing.

### AI-use disclosure

Codex CLI and ChatGPT were used for coding assistance.

### Author contributions

All authors contributed to the study design, data analysis, interpretation, and preparation and revision of the manuscript, and approved the final version.

### Funding

The authors received no specific funding for this work.

### Competing interests

The authors declare no conflicts of interest.

## Notes

### Competing Interest Statement

The authors have declared no competing interest.

### Author Declarations

The source data were openly available to the public before the initiation of this study: the BUU lumbar spine radiograph dataset, Burapha University, at https://services.informatics.buu.ac.th/spine/ (accessed 30 December 2025). The analysed 2,000-case subset is a public release of that dataset.

